# Cell-oriented virtual spatial transcriptomics from hematoxylin and eosin stained slides and matched bulk RNA in a pan-cancer real-world cohort

**DOI:** 10.64898/2026.12.18.26370668

**Authors:** Yajas Shah, Tianyou Luo, Hamed Aghdam, Bolesław Osinski, Carlos Ronchi, Christine M. Hoeman, Stanislaw Szydlo, Zachary L. Chelsky, Ryan D. Jones, Maureen Carey, Aaron Chiou, Caitlin McWilliams, Kate Sasser, Razik Yousfi, Justin Guinney, Donghun Lee, Chi-Sing Ho

## Abstract

Spatial transcriptomics (ST) maps the tumor microenvironment (TME) and supports immuno-oncology biomarker discovery, but its cost and complexity limit its use in large clinical cohorts. Predicting spatial gene expression from routine hematoxylin and eosin (H&E) slides offers a scalable alternative, yet existing models are largely trained on spot-based data, small cohorts, or targeted gene panels. Here, we present Virtual ST (VST), a model that predicts whole-transcriptome spatial expression from H&E using Virchow2 pathology foundation model features, with optional conditioning on matched bulk RNA. We trained and validated VST on a pan-cancer Visium HD dataset comprising 387 formalin-fixed, paraffin-embedded tumor samples from 384 patients across nine cancer types. Predictions are centered on segmented nuclei and aggregated within a tunable radius. In held-out samples, the top quartile of 18,132 genes (> 4,500 genes) achieved Spearman correlations > 0.56. Predictions captured immune (*CD3E*, ρ = 0.45; *HAVCR2*, ρ = 0.36), tumor epithelial (*KRT18*, ρ = 0.82; *TACSTD2*, ρ = 0.56), and stromal (*COL3A1*, ρ = 0.79) expression patterns. VST outperformed DeepSpot on held-out non-small cell lung cancer (NSCLC) samples and generalized to HEST benchmark tasks. Bulk RNA conditioning further improved accuracy in every cohort. Among 121 patients with NSCLC receiving first-line pembrolizumab, spatial heterogeneity of predicted *HAVCR2* (TIM-3) expression was associated with shorter real-world progression-free survival (Hazard ratio (HR), 1.77, p = 0.042), whereas no association was detected for measured bulk *HAVCR2* expression. VST enables scalable spatial characterization of the TME from routine H&E in large clinical cohorts.

## Introduction

Spatial organization of the tumor microenvironment (TME), including the composition, location, and interactions of malignant, immune, and stromal cells, influences tumor progression and response to therapy (J. Chen et al. 2024; Galon et al. 2006; Keren et al. 2018; Jackson et al. 2020). Recent advances in sequencing-based spatial transcriptomics (ST) platforms enable whole-transcriptome profiling at subcellular resolution in formalin-fixed, paraffin-embedded (FFPE) tissue. Visium HD achieves this resolution using a continuous grid of 2 × 2 µm features, allowing expression measurements to be assigned to segmented cells (Oliveira et al. 2025). However, high costs, the need for dedicated tissue sections, and complex workflows limit the scale of ST studies. Published cohorts rarely exceed a few hundred samples, and few include the clinical annotations needed to discover and validate spatial biomarkers (Harnik et al. 2024; Pei et al. 2025; Jia et al. 2025). By contrast, hematoxylin and eosin (H&E) stained sections are routinely prepared for nearly all tumor specimens, many of which also have bulk RNA sequencing data from clinical molecular profiling. However, bulk assays average expression across the specimen and cannot resolve the spatial distribution of key biomarkers such as immune checkpoints. Inferring spatial gene expression from these routinely collected data would enable spatial analyses across large retrospective cohorts.

Earlier studies have shown that histology encodes substantial transcriptional information. Several groups have predicted bulk tumor expression from whole-slide images across 28 cancer types (Schmauch et al. 2020; McCaw et al. 2024; Hoang et al. 2024). ST-Net showed that local expression of more than 100 genes could be predicted from H&E in breast cancer using spatially resolved training data (He et al. 2020). Newer methods have used pathology foundation model features (X. Wang et al. 2022; Vorontsov et al. 2024; R. J. Chen et al. 2024), spatial context from neighboring tissue (Nonchev, Manaiev, et al. 2025; Nonchev, Dawo, et al. 2025), and larger training cohorts. Predicted spatial profiles have been linked to clinical outcome and treatment response in breast cancer (Shulman et al. 2026). However, a systematic comparison of 11 methods found that no approach performed best across datasets and evaluation criteria, and that more complex architectures were not consistently better (H. Wang et al. 2025).

Current approaches share several limitations. Most models are trained on spot-based ST, in which each 55 µm Visium spot aggregates expression across multiple cells. Predictions are therefore tied to a fixed spatial grid and not to individual cells. Training sets are generally small, limited to one cancer type, or restricted to targeted gene panels, so it is unclear how well these models generalize across tumor types and across the transcriptome. Models also typically use histology alone, even though matched bulk RNA is often available. Bulk expression has been combined with histology before, but the resulting spatial predictions were not evaluated against measured spatial ground truth (Baul et al. 2024).

Here we present Virtual ST (VST), a model that predicts whole-transcriptome spatial gene expression from H&E images, either alone or conditioned on matched bulk RNA. We trained VST on a pan-cancer Visium HD dataset of 387 FFPE tumor samples from 384 patients across nine cancer types, with same-slide H&E whole-slide images and bulk RNA-seq for 364 samples. Each prediction is centered on a detected nucleus and models expression aggregated within a specified radius as a negative binomial distribution over 18,132 genes. This makes spatial scale (ie, aggregation radius) an adjustable parameter of the model. VST outperformed DeepSpot on held-out NSCLC samples and generalized to external HEST benchmark tasks (Jaume et al. 2024; Nonchev, Dawo, et al. 2025). Conditioning on bulk RNA further improved prediction accuracy in all cancer cohorts evaluated. In patients with NSCLC receiving first-line pembrolizumab, spatial heterogeneity of predicted *HAVCR2* (TIM-3) expression was associated with real-world progression-free survival, whereas measured bulk and median predicted expression were not. These results suggest that spatial gene expression inferred from routinely collected H&E slides and bulk RNA could extend spatial analysis of the TME to large, clinically annotated cohorts, enabling the discovery of spatial biomarkers at a scale not feasible with direct measurement.

## Results

### A pan-cancer Visium HD resource supports whole-transcriptome spatial prediction

Despite rapid advances in spatial transcriptomics platforms, high assay costs and complexity of experimental workflows have confined ST to exploratory research rather than routine clinical practice. High-resolution H&E images, on the other hand, are routinely collected across oncology workflows and contain rich morphological information about the tumor microenvironment. Generating virtual ST profiles from H&E images will unlock great opportunities for investigating individual patients’ TME, though the utility of such predictions depends fundamentally on the resolution and plexity of the underlying training data. Unlike lower-resolution spot-based ST, Visium HD’s continuous 2 µm resolution paired with same-slide H&E provides an ideal ground truth for modeling spatial gene expression patterns at cellular resolution. Capturing whole-transcriptome expression from archival FFPE tissue enables unbiased investigation of the TME and ensures the predictive model represents real-world clinical preparation settings.

To enable high-resolution virtual spatial transcriptomics at the whole-transcriptome level, we assembled one of the largest pan-cancer Visium HD datasets reported to date, comprising 387 tumor samples from 384 patients with matched H&E whole-slide images (WSIs), together with bulk RNA-seq profiles for 364 samples (Supplementary Table 1). The cohort spans nine different cancer types, with the model development driven by three major cancer types: non-small cell lung cancer (NSCLC, n=105), colorectal cancer (CRC, n=180), and breast cancer (BC, n=59). Samples from these three cancer types were divided into training (n = 225), validation (n=56) and test (n=63) sets. 43 samples from five additional cancer types (head and neck, pancreatic, kidney, prostate, ovarian and gastroesophageal) were held out entirely and added to the test set (n = 106 in total) to test model generalization to unseen cancer types (Fig. 1A). Samples were collected through surgical resection (n=198), core needle biopsy (n=93) or other biopsy procedures (n=96) (Fig. 1B). Two-thirds of the samples were from primary tumors (n=265) while the remaining samples spanned a wide range of metastatic sites, most commonly liver, lymph nodes and brain (Fig. 1C). Each sample contained a median of 149,599 segmented cells (interquartile range 56,059-223,747), with similar distributions across splits (Fig. 1D).

**Figure 1.**
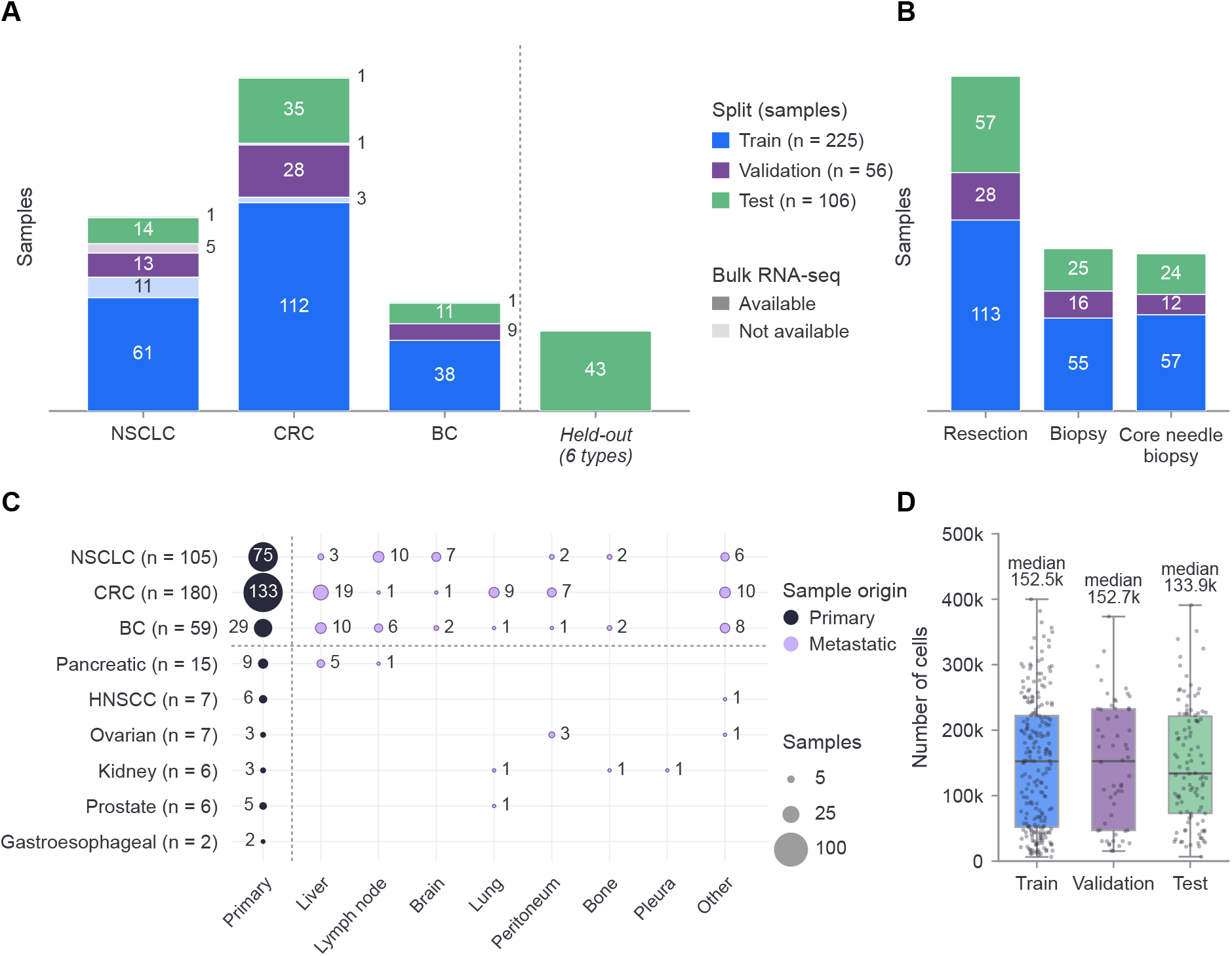
Overview of the pan-cancer Visium HD dataset. (A) Number of samples per cancer type, colored by data split: training (blue), validation (purple) and test (green). Darker shading marks samples with matched bulk RNA-seq; lighter shading marks samples without it. Samples from five additional cancer types were held out of model development and included only in the test set (right of dashed line). Numbers in each bar give sample counts. (B) Number of samples by collection procedure, colored by data split as in a. (C) Sample origin and tissue site by cancer type. Dark circles indicate primary tumors, and violet circles indicate metastases by site. Circle area is proportional to the number of samples, which is also given next to each circle. Cancer types below the dashed line were held out of training. (D) Number of segmented cells per sample in each data split. Points are individual samples. Boxes show the median and interquartile range, and whiskers extend to [1.5 × the interquartile range / the full range]. Median values are shown above each box. NSCLC, non-small cell lung cancer; CRC, colorectal cancer; HNSCC, head and neck squamous cell carcinoma; BC, breast cancer.

### Histology predicts spatial gene expression across the transcriptome

We trained a model to predict expression for 18,132 genes from Virchow2 features extracted from 112 µm × 112 µm H&E tiles centered on cell nuclei (Supplementary Table 2). For each gene, we constructed prediction targets by summing expression over cells within a tunable radius, *r*, around the central nucleus (Fig. 2A). Setting *r* to zero would restrict the target to expression assigned to the central nucleus, whereas a radius of 56 µm aggregates expression over a neighborhood comparable in scale to the image tile. Larger neighborhoods pool expression from more cells, reducing target sparsity. This design anchors predictions to cell nuclei, with the aggregation radius defining the tissue neighborhood represented by each prediction (Fig. 2B).

**Figure 2.**
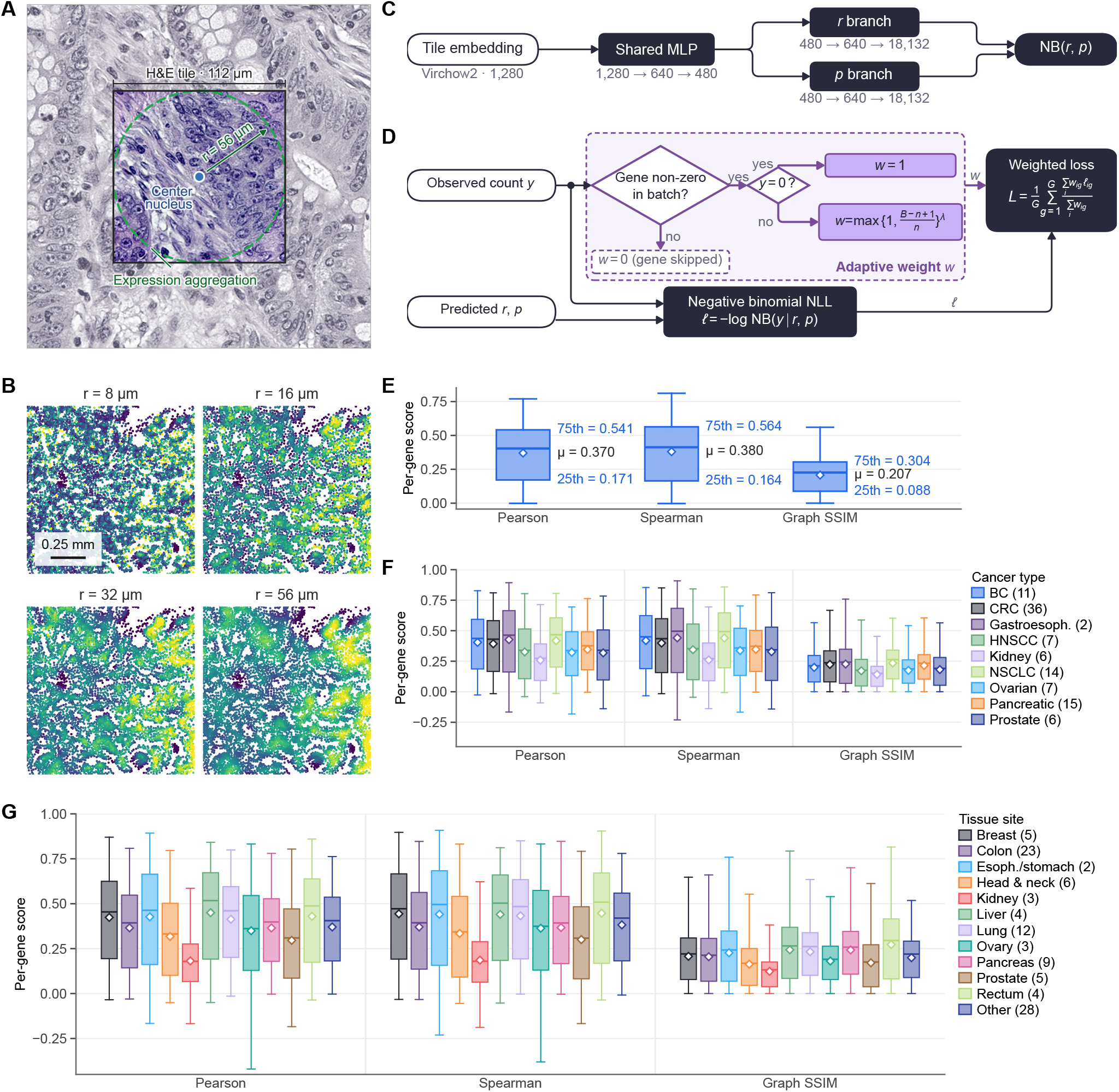
Pan-cancer Visium HD dataset, model design and transcriptome-wide performance. (A) Construction of expression targets. Each prediction is centered on a segmented nucleus (blue dot). The model input is the 112 × 112 µm H&E tile centered on that nucleus (solid square). The expression target is each gene’s counts summed over all cells within the aggregation radius (dashed circle; 56 µm shown). (B) Measured KRT18 expression targets in a representative sample at aggregation radii of 8, 16, 32 and 56 µm. Larger radii pool expression from more cells, which reduces sparsity at the cost of spatial specificity. (C) Model architecture. For each segmented nucleus, a 1,280-dimensional Virchow2 embedding of the H&E tile is passed through a shared multilayer perceptron (MLP; 1,280 → 640 → 480). Two branches with identical structure (480 → 640 → 18,132) predict the gene-specific total count r and success probability p of a negative binomial (NB) distribution for each of 18,132 genes. (D) Adaptively weighted NB loss. The negative log-likelihood of each observed count under the predicted NB(r, p) is weighted by w. Zero counts receive unit weight, non-zero counts are upweighted according to their rarity in the mini-batch, and genes with no non-zero counts in the batch are excluded. The weighted loss is normalized within each gene and averaged across genes. (E) Gene-level test-set performance of the model trained at a 56 µm aggregation radius, measured by Pearson correlation, Spearman correlation and Graph SSIM. For each gene, metrics were computed within each test whole-slide image and averaged across slides (macro-averaging). Boxes show the interquartile range across genes, with the median (solid line) and mean (circle); whiskers show the full range. (F) Gene-level performance as in f, stratified by cancer type. Numbers in parentheses give the number of test samples per cancer type. (G) Gene-level performance as in f, stratified by tissue site. Numbers in parentheses give the number of test samples per site.

Our model uses a shared fully connected backbone and two output heads to predict the parameters of a negative binomial distribution for each gene (Fig. 2C, Methods). To account for sparse expression targets, we trained the model with adaptive loss weighting, giving greater weight to observations with nonzero expression. These weights were adjusted for each gene based on the proportion of zeros in each training mini-batch (Fig. 2D, Methods).

We evaluated predictions using Spearman correlation, Pearson correlation and graph structural similarity index measure (Graph-SSIM), summarizing performance through macro- and micro-averaging (Methods). For macro-averaging, we calculated each gene’s metrics within each test whole-slide image (WSI), then averaged across WSIs, giving each slide equal weight. For micro-averaging, we pooled predictions and measured expression across all test WSIs before calculating each gene’s metrics, giving greater influence to slides with more observations. Macro-averaged correlations summarize within-slide spatial agreement, whereas pooled correlations reflect both within-slide and between-sample variation.

For the model trained with a 56 µm aggregation radius, macro-averaged Spearman correlations were below 0.164 for the lowest-performing 25% of genes and above 0.564 for the highest-performing 25%, comprising more than 4,500 genes. Gene-level distributions of macro-averaged Spearman correlation, Pearson correlation and Graph SSIM are shown for the full test set (Fig. 2E), by cancer type (Fig. 2F) and by tissue site (Fig. 2G).

### Spatial predictions capture tumor, immune and stromal expression patterns

Qualitative comparison of predicted expression maps with measured expression, H&E images and pathologist annotations showed correspondence with tissue compartments (Fig. 3A). Predicted expression of the tumor epithelial markers *KRT18* (test-set Spearman ρ=0.82), and *TACSTD2* (ρ=0.56) localized mainly to annotated tumor regions, with little or no signal in the illustrated stromal and benign epithelial regions. Predicted *HAVCR2* (ρ=0.36), *CD3E* (ρ=0.45) and *TIGIT* (ρ=0.41) expressions agreed visually with measured expression in lymphocyte-rich regions, including areas of immune infiltration into tumors. Predicted expression of the fibroblast marker *COL3A1* (ρ=0.79) localized to annotated stromal compartments.

**Figure 3.**
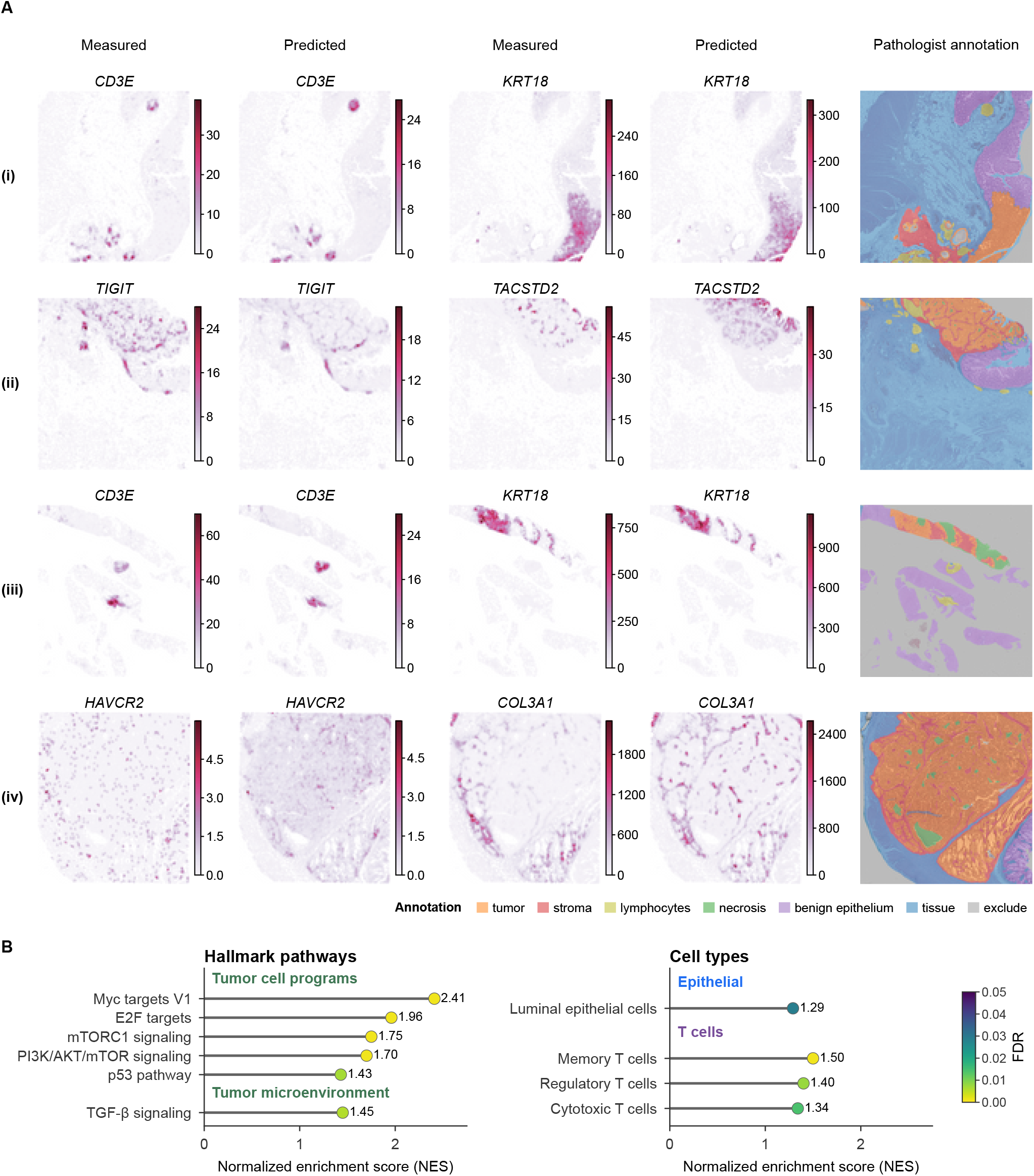
Visualizations of VST spatial maps and GSEA analysis. (A) Spatial maps of measured and predicted expression for immune (left pair) and tumor/stromal (right pair) marker genes in four representative tissue sections (i–iv), shown with the corresponding pathologist annotation (right). Measured, observed Visium HD expression; Predicted, predicted by VST from the matched H&E image. Annotations mark tumor, stroma, lymphocytes, necrosis, benign epithelium, other tissue, and excluded or out-of-field regions. (B) Gene set enrichment analysis (GSEA) of genes ranked by the Pearson correlation between predicted and measured expression across cells, tested against Hallmark pathways (left) and PanglaoDB (right). Lollipop length and the number beside each marker give the normalized enrichment score (NES); marker color gives the false discovery rate (FDR). Shown are selected gene sets with FDR < 0.05, grouped by biological theme.

To identify biological programs associated with prediction accuracy, we ranked genes by test-set macro-averaged Pearson correlation and performed preranked gene set enrichment analysis (GSEA) using the MSigDB Hallmark collection and marker sets for 30 tumor microenvironmental cell types from PanglaoDB (Methods) (Subramanian et al. 2005; Liberzon et al. 2015; Franzén et al. 2019). Well-predicted genes were enriched for tumor-intrinsic proliferation and growth-associated programs, including *MYC* targets (normalized enrichment score [NES] = 2.41), E2F targets (NES = 1.96), mTORC1 signaling (NES = 1.75) and the p53 pathway (NES = 1.43; all FDR < 0.05; Fig. 3B). Among TME cell types, memory T-cell (NES = 1.50), regulatory T-cell (NES = 1.40), and cytotoxic T cells (NES = 1.34) markers were also significantly enriched, together with TME-related pathways such as TGF-β signaling (NES = 1.45).

Repeating the analysis with genes ranked by Spearman correlation gave broadly concordant results (ρ = 0.88 between NES across all gene sets; Supplementary Fig. 1). Tumor-associated programs remained significantly enriched. While cell-type marker enrichments were more sensitive to the ranking metric, the lymphoid signatures remained positively enriched despite not reaching statistical significance. Together, these findings link higher gene-level prediction accuracy to tumor-associated programs and immune components of the TME.

### Cell-oriented aggregation defines the spatial scale of expression prediction

To assess how spatial scale affected prediction performance, we trained separate models using aggregation radii of 8, 16, 32 and 56 µm. Spearman correlation, Pearson correlation and graph SSIM generally increased with aggregation radius (Supplementary Fig. 2A-C). Targets at 8 µm were sparser and had a narrower expression range than those at larger radii. Aggregating expression across more cells reduced sparsity and may also have smoothed local measurement noise. These findings highlight a trade-off between spatial specificity and prediction performance: smaller radii define more localized expression targets, whereas larger radii yield greater agreement with measured expression at the neighborhood level.

### VST outperforms DeepSpot and generalizes zero-shot to the HEST benchmark

We compared VST with DeepSpot, a model that predicts spatial gene expression from H&E images using pathology foundation model features from each tile, its subregions and neighboring tiles (Nonchev, Dawo, et al. 2025). We applied DeepSpot’s released NSCLC model to our 15 internal NSCLC test samples without retraining (Methods). Against raw-count ground truth, VST outperformed DeepSpot in all 15 samples (Table 1), with higher Pearson correlations (mean, 0.528 versus 0.313; two-sided Wilcoxon signed-rank test, p = 6.1 × 10⁻⁵) and Spearman correlations (mean, 0.567 vs 0.335; p = 6.1 × 10⁻⁵). We also repeated the comparison with the ground truth and VST’s predictions both transformed to log1p-CP10k (see Methods). VST again outperformed DeepSpot in all 15 samples by Pearson correlation (mean, 0.249 vs. 0.134; p = 6.1 × 10⁻⁵) and in 13 of 15 by Spearman correlation (mean, 0.230 vs. 0.180; p = 0.002; Table 1). The two models were also compared to a baseline predicting every gene as the cell’s library size (Methods). After log1p-CP10k normalisation, VST exceeded this baseline in all 15 samples by Pearson correlation, while DeepSpot exceeded its baseline in only 6/15 samples (Supplementary Fig. 3).

**Table 1.** Comparison with DeepSpot. VST and DeepSpot performance on 15 internal NSCLC test samples. Correlations between predicted and measured expression were computed per gene across the same 5, 000 cells per sample, averaged over the 4,780-4,782 genes shared by both models, and then averaged across samples. Ground truth is each gene’s raw counts summed over all cells within 56 µm of each cell, scored either as raw counts or after log1p-CP10k normalisation. VST - DeepSpot is the mean paired difference across samples, with its P value from a two-sided Wilcoxon signed-rank test. Samples VST higher is the fraction of samples in which VST’s correlation exceeds DeepSpot’s.

| **Scale** | **Metric** | **DeepSpot** | **VST** | **VST − DeepSpot** | **Samples VST higher** | **Wilcoxon *P*** |
|---|---|---|---|---|---|---|
| Raw counts | Pearson | 0.313 | **0.528** | +0.215 | 15/15 | 6.1 × 10<sup>−5</sup> |
|  | Spearman | 0.335 | **0.567** | +0.232 | 15/15 | 6.1 × 10<sup>−5</sup> |
| log1p-CP10k | Pearson | 0.134 | **0.249** | +0.116 | 15/15 | 6.1 × 10<sup>−5</sup> |
|  | Spearman | 0.180 | **0.230** | +0.050 | 13/15 | 2.0 × 10<sup>−3</sup> |

VST was trained on data from the same platform and laboratory as these test samples, whereas DeepSpot was not. To assess generalization beyond this setting, we evaluated VST on the lung adenocarcinoma (LUAD), colon adenocarcinoma (COAD), pancreatic adenocarcinoma (PAAD), and skin cutaneous melanoma (SKCM) tasks of the HEST benchmark (Jaume et al. 2024). These were the only HEST benchmark tasks for which all images and expression data were licensed for commercial use (Methods). We evaluated our model under two conditions; 1) task-restricted, trained on 50 HVGs (49 HVGs in the case of SKCM), 2) full-model, trained on the full panel of 18,132 genes (Methods). The task-restricted models achieved mean Pearson correlations of 0.511 on LUAD (2 slides), 0.430 on COAD (4 slides), 0.453 on PAAD (3 slides), 0.489 on SKCM (2 slides) without any training on HEST data (Table 2). The full model achieved lower correlations on the same genes (LUAD, 0.500; COAD, 0.422; PAAD 0.389; SKCM 0.352 Table 2), suggesting a trade-off between transcriptome-wide coverage and accuracy on these specific gene panels. These results indicate that VST generalizes to data generated at other institutions and on other spatial platforms for cancer types represented in training.

**Table 2.** Evaluation on the HEST Benchmark. Performance of indication-specific (50HVG) and full-panel models on subset of HEST Benchmark. Macro-averaged mean Pearson and Spearman correlations between predicted and measured expression of each cancer type’s 50 highly variable genes, averaged across genes and then across slides (LUAD, n = 2; COAD, n = 4; PAAD, n = 3; SKCM, n = 2

|  |  | **Correlation** |  | **Genes** |  | **Slides** |
| **Task** | **Model** | **Mean Pearson** *r* | **Mean Spearman** *ρ* | **Trained** | **Evaluated** | **Evaluated** |
|---|---|---|---|---|---|---|
| LUAD | 50HVG | 0.511 | 0.547 | 50 | 50 | 2 |
|  | Full panel | 0.500 | 0.546 | 18,132 | 50 | 2 |
| COAD | 50HVG | 0.430 | 0.459 | 50 | 50 | 4 |
|  | Full panel | 0.422 | 0.476 | 18,132 | 50 | 4 |
| PAAD | 50HVG | 0.453 | 0.419 | 50 | 50 | 3 |
|  | Full panel | 0.389 | 0.374 | 18,132 | 50 | 3 |
| SKCM | 50HVG | 0.489 | 0.471 | 49 | 49 | 2 |
|  | Full panel | 0.352 | 0.447 | 18,132 | 49 | 2 |

All models were trained on the same 253 slides and applied to HEST without additional training.

### Matched bulk RNA improves spatial prediction

Next, we asked whether a matched bulk RNA-seq profile improves spatial expression prediction beyond the image-only model. We evaluated this in the subset of samples with matched bulk RNA, training and evaluating all four models on the same sample splits and the same 17,744 genes shared between the bulk and spatial assays. The models were trained on three cancer types (NSCLC, CRC and BC) and evaluated on 103 held-out test samples spanning nine cancer types, including six absent from training.

Our multimodal model adds bulk information in two ways (Fig. 4A). First, it shifts each gene’s predicted expression up or down for the whole sample through an offset computed from the measured bulk value for that gene and the top 64 bulk principal components (PCs; 78% training dataset variance explained). Second, it uses the same 64 PCs to scale and shift the shared image features through feature-wise linear modulation (FiLM) (Perez et al. 2017). To evaluate the contribution of each component, we trained two ablated models that retain only one of them. The offset model keeps the sample-wide shift, and the FiLM model keeps the feature modulation.

**Figure 4.**
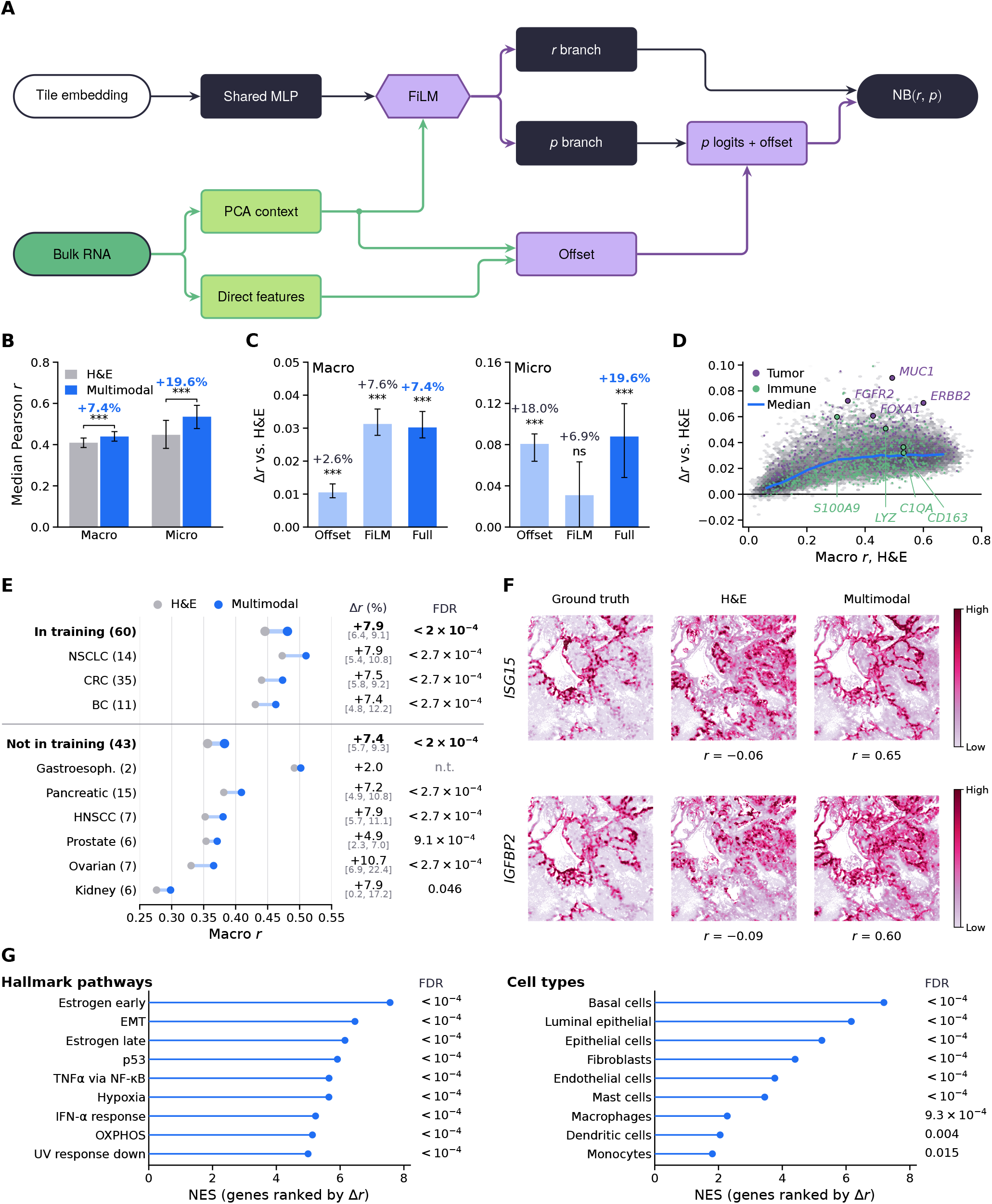
Conditioning on matched bulk RNA improves spatial expression prediction. (A) Multimodal model architecture. Tile embeddings pass through a shared MLP and a feature-wise linear modulation (FiLM) layer conditioned on the top 64 bulk RNA principal components (PCA context) before splitting into negative binomial dispersion (r) and probability (p) branches. Gene-level bulk expression (direct features) and the PCA context also generate a sample-wide offset added to the p-branch logits. (B) Median macro- and micro-averaged Pearson correlation (r) across genes for the H&E-only and multimodal models at a 56 µm aggregation radius (n = 103 test samples). Error bars indicate 95% confidence intervals (CIs) from 10,000 paired bootstrap draws across samples; values above brackets show relative improvement over H&E. (C) Change in median macro- and micro-averaged Pearson r relative to the H&E-only model (Δr) for the offset-only, FiLM-only, and full multimodal models at 56 µm. Error bars indicate 95% bootstrap CIs across samples, with relative percentage changes shown above each bar. (D) Per-gene Δr in macro-averaged correlation (multimodal minus H&E) versus baseline H&E macro-averaged r across 17,743 expressed genes (hexagonal log-density). LRRC70 was excluded since ground truth gene expression was undetectable across the entire test set. The blue curve shows the running median across 20 equal-frequency bins of baseline r. Tumor/epithelial (purple) and immune (green) marker genes from PanglaoDB are overlaid, with representative genes labeled. (E) Median macro-averaged Pearson r at 56 µm for the H&E-only (gray) and multimodal (blue) models across cancer cohorts included in training (n = 60 samples) and absent from training (n = 43 samples). Sample counts are in parentheses, and bold rows show pooled estimates within each group. Right columns report relative percentage change [95% CI] and Benjamini–Hochberg FDR from 10,000 paired bootstrap draws across samples (n.t., not tested, n < 5). (F) Ground-truth and predicted spatial expression maps for ISG15 and IGFBP2 in a held-out metastatic CRC sample, with within-sample Pearson r shown beneath each prediction. (G) Preranked GSEA (10,000 permutations) of genes ranked by per-gene Δr in macro-averaged correlation, showing normalized enrichment scores (NES) and permutation FDR values for the top enriched MSigDB Hallmark pathways (left) and enriched PanglaoDB tumor-microenvironment cell-type signatures (right; FDR < 0.05). In (B) and (C), ***p < 0.001; ns, not significant (two-sided paired bootstrap across samples).

At a 56 µm aggregation radius, the multimodal model achieved higher macro- and micro-averaged Pearson correlations than the image-only model (Fig. 4B). Relative to the image-only model, median macro-averaged correlation across genes increased by 7.4%, from 0.409 to 0.439 (Δr = 0.030; p < 2 × 10⁻⁴, paired bootstrap across samples), and median micro-averaged correlation increased by 19.6%, from 0.448 to 0.536 (Δr = 0.088; p < 2 × 10⁻⁴). Ablation analyses showed complementary contributions of the two components (Fig. 4C). Relative to the image-only model, the offset model primarily improved micro-averaged correlation (+18.0%, p < 2 × 10⁻⁴; macro-averaged +2.6%, p < 2 × 10⁻⁴), whereas the FiLM model primarily improved macro-averaged correlation (+7.6%, p < 2 × 10⁻⁴) without a significant change in micro-averaged correlation (+6.9%, p = 0.054). Similar relative improvements were observed across aggregation radii of 8–56 µm (+4.7% to +7.4% for macro-averaged and +16.9% to +22.5% for micro-averaged correlation; p < 2 × 10⁻⁴ at each radius; Supplementary Fig. 4A), indicating that the benefit of bulk conditioning persisted across the evaluated spatial scales. At 56 µm, macro-averaged correlation was higher for 99.6% of genes (Fig. 4D) and in 97 of 103 test samples (paired Wilcoxon p = 1.3 × 10⁻¹⁷; Supplementary Fig. 4B).

Across cancer cohorts, the multimodal model achieved higher macro-averaged correlation in all eight cohorts with at least five test samples, from +4.9% in prostate cancer to +10.7% in ovarian cancer (FDR ≤ 0.046; gastroesophageal cancer, n = 2, +2.0%, not tested; Fig. 4E). Pooled across the six cancer types absent from training (n = 43), macro-averaged correlation increased by 7.4% (FDR < 2 × 10⁻⁴), comparable to the 7.9% increase in the three cancer types included in training (n = 60, FDR < 2 × 10⁻⁴). Micro-averaged correlation rose by 11.5% in trained cancer types (FDR = 0.001) and by 31.5% in unseen cancer types (FDR < 4 × 10⁻⁴), reaching significance in every tested cohort (FDR < 0.05) except ovarian cancer (+11.8%, FDR = 0.49; Supplementary Fig. 4C).

We next examined which genes and biological programs benefited most from bulk conditioning. Per-gene Δr in macro-averaged correlation increased with baseline image-only accuracy (Spearman ρ = 0.61), with large improvements in tumor (*MUC1*, *FGFR2*, *ERBB2*, *FOXA1*) and immune markers (*S100A9*, *LYZ*, *C1QA*, *CD163*; Fig. 4D). Bulk conditioning also recovered spatial expression patterns missed by the image-only model, such as *ISG15* (r = −0.06 vs. 0.65) and *IGFBP2* (r = −0.09 vs. 0.60) in a metastatic CRC sample (Fig. 4F), and improved predictions for tumor and stromal markers in NSCLC (*HOPX*, r = −0.01 vs. 0.62; *ACTA2*, r = 0.51 vs. 0.61) and CRC (*MUC1*, r = 0.50 vs. 0.87; *FN1*, r = 0.54 vs. 0.68; Supplementary Fig. 4D). GSEA, with genes ranked by their change in macro-averaged correlation relative to the image-only model, showed that bulk conditioning preferentially improved estrogen response, epithelial–mesenchymal transition, p53, TNF-α/NF-κB, hypoxia and interferon-α Hallmark pathways, as well as epithelial, stromal and myeloid cell-type signatures (Fig. 4G; FDR < 0.05).

### Predicted HAVCR2 expression heterogeneity is associated with clinical outcome

We next examined whether heterogeneity in H&E-inferred expression profiles was associated with clinical outcome, focusing on *HAVCR2*, which encodes the immune checkpoint TIM-3. We used H&E-only predictions at a 56 µm aggregation radius. In two illustrative biopsies selected without reference to outcome, similar measured bulk and mean predicted *HAVCR2* expression accompanied contrasting whole-image coefficients of variation (CV; Fig. 5A). These examples distinguish overall expression abundance from variability within a sample.

**Figure 5.**
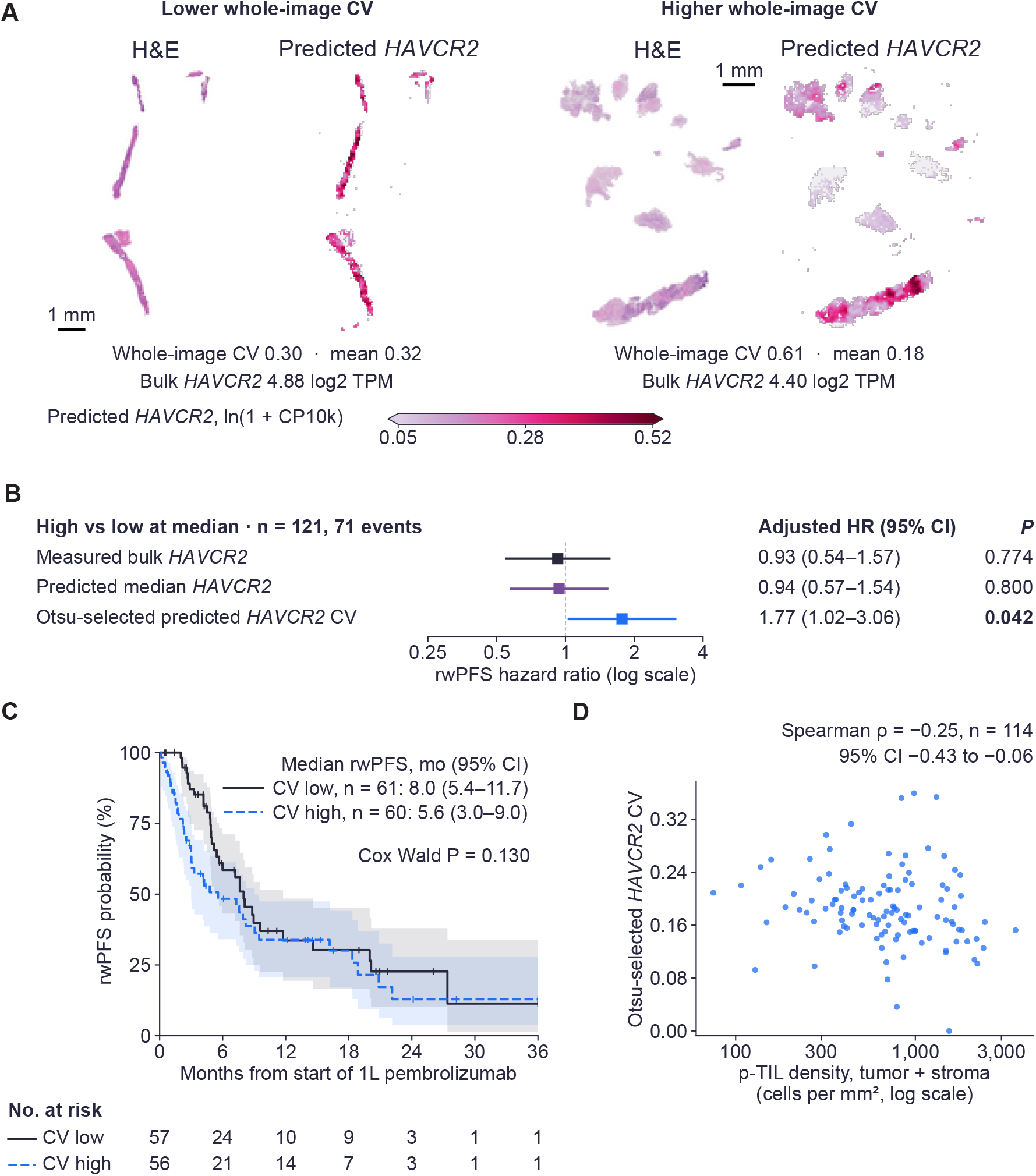
H&E-inferred TIM-3 expression variability and its relationship with clinical outcome and lymphocyte density. Analyses include patients with non-small cell lung cancer receiving first-line pembrolizumab monotherapy. (A) H&E images and corresponding predicted HAVCR2 (TIM-3) expression maps for two biopsies selected without reference to outcome, with similar measured bulk and mean predicted expression but contrasting whole-image coefficients of variation (CV). Maps and displayed expression summaries use all prediction locations, not only Otsu-retained locations. Observation-level predictions were normalized as ln(1 + 10,000 × predicted HAVCR2 / sum of predictions across 18,132 genes). Both maps use the same expression color scale. Points represent prediction locations rather than measured cell footprints. The higher-CV image is cropped for display to the tissue-containing scan region; reported expression summaries use the full sample. (B) Separate adjusted delayed-entry Cox models comparing median-high versus median-low measured bulk TIM-3, whole-image median predicted TIM-3 and Otsu-selected predicted TIM-3 CV on the same 121 patients with 71 rwPFS events. For Otsu-selected CV, an image-specific expression threshold was determined using Otsu’s method with 256 equal-width histogram bins. Predictions at or above the threshold were retained, and CV was calculated as their sample standard deviation divided by their arithmetic mean. The subsequent patient-level high/low classification used the corresponding 121-patient median for each readout; values strictly above the median were classified as high and ties as low. Models adjusted for age, histology, PD-L1 category, ECOG performance status, liver, brain or bone metastasis, and specimen type. Seven missing ages were singly imputed to 72 years, with a missing-age indicator included. Points and horizontal bars indicate hazard ratios and 95% confidence intervals; the dashed vertical line indicates a hazard ratio of 1. Displayed p-values are two-sided Cox Wald p-values. (C) Unadjusted delayed-entry Kaplan–Meier estimates of rwPFS using the same Otsu-selected CV cutoff and patients as in panel b (CV-low, n=61; CV-high, n=60). Shading indicates pointwise 95% confidence intervals and tick marks indicate censoring. The legend reports median rwPFS; the table shows delayed-entry numbers at risk. The displayed p-value is from an unadjusted delayed-entry Cox Wald test, distinct from the adjusted Wald test in panel b. (D) Otsu-selected TIM-3 CV versus pathology-derived tumor-and-associated-stroma p-TIL density in 114 patients with paired measurements from the 121-patient analysis population; seven patients lacked finite p-TIL measurements. The horizontal axis uses a log1p display transformation. Spearman correlation was calculated from the original paired values, with a percentile 95% confidence interval obtained from 2,000 paired patient bootstrap resamples (seed 42).

For the outcome analysis, we quantified variability within the higher-expression portion of each image. We applied an image-specific threshold, computed using Otsu, to the distribution of log-normalized (log1p-CP10k) predicted HAVCR2 values across all prediction locations in each image and calculated the coefficient of variation (CV) among predictions at or above that threshold (Methods). We compared this Otsu-selected CV with measured bulk *HAVCR2* and whole-image median predicted *HAVCR2* expression in patients with NSCLC receiving first-line pembrolizumab monotherapy.

Among 121 patients with 71 real-world progression-free survival (rwPFS) events, above-median Otsu-selected *HAVCR2* CV was associated with a higher hazard of progression or death after adjusting for baseline clinical and biospecimen characteristics (hazard ratio [HR], 1.77; 95% CI, 1.02–3.06; p = 0.042; Fig. 5B). The corresponding adjusted estimates were HR 0.93 (95% CI, 0.54–1.57; p = 0.774) for measured bulk expression and HR 0.94 (95% CI, 0.57–1.54; p = 0.800) for whole-image median predicted expression. Delayed-entry Kaplan–Meier estimates gave median rwPFS of 5.6 months in the CV-high group and 8.0 months in the CV-low group (60 and 61 patients, respectively; unadjusted Cox Wald p = 0.130; Fig. 5C). The same model applied to eight other predicted immune-related genes gave hazard ratios of similar direction and magnitude for six checkpoint genes whose expression heterogeneity was correlated with that of *HAVCR2* (HR, 1.29–1.88), but not for *VEGFA* or *CD276* (Supplementary Fig. 5A-C).

We then studied whether Otsu-selected *HAVCR2* CV was a proxy for lymphocyte abundance. In NSCLC, TIM-3 is upregulated on dysfunctional CD8⁺ tumor-infiltrating T cells and on tumor-infiltrating regulatory T cells (Gao et al. 2012; Thommen et al. 2015). However, it is also expressed by natural killer (NK) cells and myeloid cells (Wolf et al. 2020), and single-cell analysis of NSCLC found higher TIM-3 levels in NK cells and macrophages than in T cells (Datar et al. 2019). Predicted *HAVCR2* expression may therefore reflect lymphocyte content, other TIM-3-expressing cell populations, or both. We compared Otsu-selected *HAVCR2* CV with pathology-derived tumor-infiltrating lymphocyte (p-TIL) density in tumor and associated stroma (Osinski et al. 2025, 2026). Among 114 patients with paired measurements, CV was inversely correlated with p-TIL density (Spearman ρ = −0.247; patient-bootstrap 95% CI, −0.428 to −0.057; Fig. 5D). Higher variability in predicted *HAVCR2* expression therefore tended to occur in tumors with fewer lymphocytes. Because the correlation was modest, Otsu-selected CV was not a close surrogate for lymphocyte density. These exploratory findings relate variability within the higher-expression portion of predicted *HAVCR2* profiles to clinical outcome and lymphocyte density.

## Discussion

Our work suggests that routine H&E slides can be used to reconstruct high-definition, whole-transcriptome spatial expression across cancer types, and that this reconstruction improves when predictions are additionally informed by matched bulk RNA. Trained on one of the largest real-world Visium HD dataset to date, spanning over 50 million cells from 9 tumor types sourced from primary and metastatic cancers, the model recovered spatially coherent expression for thousands of genes, including the epithelial, stromal, and immune programs that define the tumor microenvironment (Fig. 3A). It also transferred without fine-tuning to external datasets generated on a different platform (Table 2) and to cancer types not seen during training (Fig. 1A, 3F, Table 1).

Two modeling choices contributed to this performance. First, a negative binomial likelihood, with loss weights adapted to each gene’s dropout rate, allowed the model to learn from sparse count data and produced a full predictive distribution for every gene at every cell (Fig. 2C-D). Second, conditioning on bulk RNA from the same specimen further improved accuracy (Fig. 4B, Supplementary Fig. 4A). Beyond accuracy, the cell-oriented design gives the model capabilities that grid-based approaches lack. Each prediction is centered on a nucleus and aggregated over a tunable radius, so spatial resolution becomes a parameter set to match the biological question, from regional programs down to near-single-cell neighborhoods, rather than a fixed property of the image grid (Fig. 2A-B).

Several groups have shown that spatial gene expression can be predicted from H&E, but each approach has been shaped by the data available to it. Path2Space used CTransPath features to predict expression on 55 µm Visium spots in breast cancer and showed that the predicted spatial subgroups stratify outcome and treatment response in The Cancer Genome Atlas (Cancer Genome Atlas Research Network et al. 2013; Shulman et al. 2026; X. Wang et al. 2022). DeepSpot improved spot-level prediction by adding spatial context, combining pathology foundation model embeddings of each spot, its sub-regions and its neighboring spots in a deep-sets architecture (Nonchev, Dawo, et al. 2025). TARIO-2 trained an autoregressive model, without a pretrained pathology encoder, on whole-transcriptome CosMx data from thousands of patients, with predictions made on 18–35 µm grids (Dalton et al. 2026). Bulk RNA has rarely been used as a model input. The closest comparable study combined bulk expression with histology features but did not evaluate the resulting spatial predictions against measured spatial data (Baul et al. 2024). In contrast, our model lets the user choose the spatial scale of each cell’s prediction, from regional down to near-cellular, and learns from matched bulk and spatial data together, so bulk RNA improves the spatial predictions themselves.

In our internal NSCLC evaluation, VST outperformed DeepSpot on every summary measure, both against raw counts and after log1p-CP10k normalization. A few factors should be considered when interpreting the comparison to DeepSpot (Table 1). VST was trained on data from the same platform and institution as the test samples, whereas DeepSpot was applied without fine-tuning. DeepSpot was trained on spot-level Visium data and was here evaluated on cell-centred neighborhoods aggregated from Visium HD. Its performance may therefore partly reflect this shift in platform, resolution and cohort, rather than architecture alone. Evaluating both models on external cohorts, and with metrics that explicitly control for library size, would help separate these effects.

Our study has a few limitations. First, evaluation near single-cell resolution is constrained by the ground truth. The low capture efficiency of Visium HD yields sparse labels at small aggregation radii, making model error difficult to separate from measurement noise, while at larger radii, overlapping neighborhoods mean that agreement largely reflects variation between tissue compartments rather than between individual cells. Validation against higher-sensitivity imaging-based platforms will be needed to establish accuracy at cellular resolution. Second, although VST transferred to external data from imaging-based platforms, this evaluation covered four cancer types and 50 genes per task, and several cancer types in our cohort were represented by a few slides. Transcriptome-wide performance in external cohorts and less common tumor types remains to be established. Finally, bulk conditioning requires matched sequencing, although the H&E-only model remains applicable where bulk RNA is unavailable.

Our real-world clinical analysis suggests that spatial heterogeneity of biomarker expression may provide prognostic information beyond overall abundance. Among patients with NSCLC receiving first-line pembrolizumab, neither measured bulk nor median predicted *HAVCR2* (TIM-3) expression was associated with rwPFS, whereas greater spatial heterogeneity of predicted TIM-3 expression was associated with a nearly twofold higher adjusted hazard of progression or death. Greater heterogeneity was also associated with lower lymphocyte density. These findings raise the possibility of localized TIM-3-rich, immune-poor niches, consistent with the implicated role of TIM-3 in T-cell exhaustion and resistance to PD-1 blockade (Fig. 5D).

These observations provide a rationale for investigating spatial TIM-3 heterogeneity as a candidate biomarker for combined TIM-3 and PD-1 blockade. Such combinations have shown limited activity in unselected patients in early-phase trials across solid tumors (Curigliano et al. 2021) and in previously treated NSCLC (Felip et al. 2025), while bispecific antibodies targeting both receptors remain in clinical development (Mei et al. 2023; Rohrberg et al. 2026). Spatial expression patterns may identify biologically distinct tumors that are not distinguished by bulk TIM-3 expression and could therefore inform biomarker analyses in trials of these agents. These features can be derived retrospectively from archived H&E slides, without additional tissue collection or molecular assays. However, because our cohort did not receive TIM-3-directed therapy, the observed association with outcome during pembrolizumab treatment does not establish predictive value for benefit from TIM-3 co-blockade.

In summary, we show that routine H&E slides, combined with bulk RNA where available, may be used to predict whole-transcriptome spatial gene expression at a resolution chosen by the user, down to the neighborhood of individual cells. Applied to archival H&E collections with matched bulk RNA and clinical follow-up, the model enables characterization of the tumor microenvironment and discovery of spatial biomarkers of treatment response across large retrospective cohorts, a scale not feasible with spatial transcriptomics assays. Our work indicates that H&E slides and bulk RNA profiles already generated in routine clinical care contain substantial information on how gene expression is organized in tissue. Much of what spatial transcriptomics measures in a few hundred tumors is therefore recoverable for every patient whose tumor has been stained and sequenced, bringing spatial biology within the scope of precision oncology.

## Methods

### Ethics and study oversight

All human biological specimens were obtained from the Tempus AI biorepository upon receiving written informed consent for research use from all patients. All patient data analyzed in this study, including clinical, molecular, spatial, and imaging data across all cohorts, were de-identified in accordance with the Health Insurance Portability and Accountability Act (HIPAA) Privacy Rule (45 CFR § 164.514).

### Multimodal Visium HD data generation

Spatial gene expression profiling for freshly cut slides (approximately 5 µm width) was performed using the Visium HD platform (10x Genomics, Pleasanton, CA, USA). Visium HD libraries were sequenced on an Illumina NovaSeq 6000 or NovaSeq X system (Illumina, San Diego, CA, USA) according to the manufacturer’s instructions. Reads were processed with Space Ranger v4.0 (10x Genomics, Pleasanton, CA, USA), and mapped to probes in the GRCh38-2020-A Visium Human Transcriptome Probe Set v2.0 (10x Genomics, Pleasanton, CA, USA).

The Visium HD dataset consisted of 387 tumor samples from 384 patients across nine cancer types, with paired Visium HD profiles and H&E whole-slide images. Matched bulk RNA-seq profiles were available for 364 samples. The bulk-conditioning analysis used the subset with paired spatial and bulk measurements and the 17,744 genes shared between the assays.

### Image representation and expression targets

H&E image tiles (112 µm × 112 µm, 0.5 microns per pixel [MPP] at 20x magnification) were centered on cell nuclei identified by Space Ranger (10x Genomics, Pleasanton, CA, USA), and tile embeddings were extracted using Virchow2 (Vorontsov et al. 2024). For each gene, expression was summed across cells within radii of 8, 16, 24, 32, 40, 48 or 56 µm around the central nucleus to construct the spatial expression target. A separate model was trained for each aggregation radius using the corresponding expression targets.

### H&E-only model architecture and training

Model architecture. Each segmented nucleus was represented by the 1,280-dimensional Virchow2 class-token embedding of a 112 × 112 µm H&E tile centered on that nucleus. A shared fully connected network with a 640-unit hidden layer and ReLU activation mapped this embedding to a 480-dimensional representation. This representation was passed to two output branches, each comprising a 640-unit hidden layer with ReLU activation followed by a linear layer with 18,132 outputs, one per gene (Figure 2C). The branches predicted the parameters of a negative binomial distribution for gene counts aggregated within the specified radius around each nucleus. One branch predicted the success probability using a sigmoid activation capped at 0.99 for numerical stability. The other predicted the positive total-count parameter using an exponential activation, with the output-layer bias initialized to 1. The mean of each predicted distribution served as the point estimate, while the full distribution could be used to derive model-based prediction intervals for each gene at each nucleus.

Loss function. The model was trained by minimizing a weighted negative binomial negative log-likelihood. To account for the sparsity of Visium HD counts, which persisted after aggregation, weights were computed separately for each gene within each mini-batch. Zero counts received a weight of 1, whereas non-zero counts were upweighted according to their rarity. The non-zero weight was 1 when approximately half or more of the nuclei had non-zero counts and increased as this fraction decreased, with an exponent of 0.9 controlling the strength of upweighting. Genes with no non-zero counts in a mini-batch were excluded from that batch’s loss. For each included gene, the weighted loss was divided by the sum of its observation weights; these normalized losses were then averaged across genes, giving each included gene equal weight in the final objective (Figure 2D).

Training. Each epoch used a randomly selected 10% subset of nuclei from every training slide, sampled without replacement. The validation set was subsampled using the same procedure. Models were trained using Adam with a learning rate of 2 × 10⁻⁶ and weight decay of 1 × 10⁻⁴. The learning rate was multiplied by 0.98 every 10 epochs. Training used a batch size of 64, gradient-norm clipping at 10, and 16-bit mixed precision on a single NVIDIA T4 GPU. Checkpoints were saved after each epoch. The same architecture and training procedure were used for all aggregation radii (8, 16, 32, and 56 µm), with only the expression targets changing.

### Model evaluation

The predicted negative binomial mean was used as the point prediction. For each gene, Pearson and Spearman correlations were summarized using two averaging schemes. For macro-averaging, correlations were computed separately within each test WSI and then averaged across WSIs, so that each slide contributed equally. This measures how well the model captures spatial variation in expression within a slide. For micro-averaging, predictions and measurements from all evaluated cells were pooled across WSIs, and a single correlation was computed per gene. Slides with more cells therefore contributed more, and the metric reflects both spatial variation within slides and differences in overall expression between samples. Spatial similarity between predicted and measured expression maps was additionally assessed using graph SSIM, an adaptation of SSIM to irregularly spaced cells (Yang et al. 2020). For each gene, local means, variances and covariance of predicted and measured expression were computed over each cell’s spatial neighborhood (k-nearest neighbors, k=15). These were combined into a local SSIM value, which was then averaged across cells. Model performance was described using the distribution of these gene-wise values.

### Comparison to DeepSpot on internal benchmark

We compared the VST model performance to another published spatial transcriptomics prediction model, DeepSpot (Nonchev, Dawo, et al. 2025). For the comparison, we selected the Lung_LUSC_LUAD_Visium release of DeepSpot, which was trained on 36 NSCLC H&E images paired with tile-level Visium gene-expression data and predicted 5,000 genes. The VST model, by comparison, was trained to predict 18,132 genes using Visium HD data at the cell-level. Evaluation was restricted to the 15 NSCLC samples in the Tempus internal test set, which comprise cell-level gene-expression profiles inferred from the Visium HD platform. To ensure a like-for-like comparison, both models were evaluated on the same 5,000 randomly selected cells per sample and on the same genes: the intersection of the two models’ gene sets, resulting in 4,780–4,782 genes per sample. Ground truth for each cell was the expression of each gene summed over all cells within a 56 µm radius, approximating the multi-cellular resolution of the Visium spots on which DeepSpot was trained.

Because DeepSpot predicts log1p-CP10k-normalised expression rather than counts (Booeshaghi et al. 2022), we repeated the comparison with the ground truth and VST’s predictions both transformed to log1p-CP10k. For cell *i* and gene *g*, with count *c_ig_*, the transformed value is

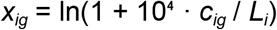

where *L_i_* = Σ*_g_*_′_ *c_ig_*_′_ is the cell’s library size. Following DeepSpot’s training preprocessing, *L_i_* was summed over all genes in DeepSpot’s reference gene table (17,747 genes) that were measured in the sample, not only over the 5,000 genes DeepSpot predicted. The same transformation, with the library size summed over the same genes, was applied to the ground-truth counts and to VST’s predicted counts. DeepSpot’s predictions were used as output, since they are already on this scale.

To estimate how much of each model’s performance could be explained by variation in total RNA alone, we also computed a baseline that carries no gene-specific information. For each cell *i*, the baseline predicts the same value for every gene: the cell’s library size *L_i_*. This was computed from the ground-truth counts as defined above, summed over the genes in DeepSpot’s reference gene table that were measured in the sample. The baseline was scored with the same correlations on the same cells and genes as the two models.

### Evaluating on subset of external HEST benchmark

The HEST-Benchmark is a standardized evaluation framework derived from the large-scale multimodal HEST-1k dataset, consisting of paired H&E images and gene expressions, and designed specifically to assess the predictive quality of visual embeddings extracted from foundation models (Jaume et al. 2024). The benchmark is structured into 10 distinct spatial gene expression prediction tasks across various cancer indications, with each task restricting its evaluation target to 50 highly variable genes (HVGs). For our evaluation, we selected the LUAD, COAD, PAAD, and SKCM HEST benchmark tasks because they satisfy two key criteria: 1) all H&E images and gene expression sets in the tasks have licenses permitting commercial use, 2) complete overlap between the 50 HVGs and our 18,132 gene internal model training panel (except for SKCM, which had 49/50 genes represented in our panel).

While the standard HEST protocol evaluates frozen visual embeddings using a PCA and Ridge regression pipeline fit independently across task-specific *k*-fold splits, our goal is to benchmark the complete end-to-end zero-shot predictive performance of our trained model architecture. To this end, we assessed our model under two distinct training regimes: (1) a task-restricted setup trained to target only the 50 HVGs specified by the HEST task, and (2) a comprehensive setup trained across our full 18,132-gene panel. All models were trained on the same 253 H&E slides, only the gene panels differ. Following the HEST benchmark protocol, performance metrics are macro-averaged by first averaging metrics per gene, and then per slide.

### Bulk RNA preprocessing

Bulk RNA sequencing was performed using the Tempus xR assay, a hybrid-capture platform based on the IDT xGen Exome Research Panel v2. The analysis included samples with paired Tempus xR and Visium HD measurements and was restricted to the 17,744 genes shared between the assays (Supplementary Table 2).

Bulk expression was quantified as log2-transformed transcripts per million (TPM). Gene-wise means and standard deviations were estimated from the training set (n = 211 biospecimens), with standard deviations below 0.05 set to 0.05 before standardization. Genes with log_2_(TPM) ≥ 1 in at least 20% of training samples were eligible for selection of the 4,000 most highly variable genes. Principal component analysis was fitted to the standardized training profiles for these genes. The first 64 PCs, which explained 78% of training-set variance, were retained as sample-level covariates. The training-derived scaling parameters and PCA projection were applied unchanged to validation and test samples.

### Bulk conditioning and training

The multimodal model extended the image-only predictor with gene-level additive conditioning and sample-level feature modulation. Standardized expression of the 17,744 shared genes contributed learned gene-specific offsets to the negative binomial probability logits, together with an additive projection of the 64 bulk PCs. In parallel, the PCs generated sample-specific scale and shift parameters for FiLM modulation of the shared image representation before the gene-specific prediction branches (Perez et al. 2017) (Fig. 4A). Context dropout of 0.2 was applied during training. All bulk-conditioning parameters were initialized to zero. The Additive and FiLM ablations retained only their respective conditioning components.

The image and bulk-conditioning components were optimized jointly for five epochs. At each epoch, 10% of observations from each training sample were selected without replacement and shuffled. Training used batches of 1,024 observations and AdamW with an initial learning rate of 3 × 10⁻⁴, weight decay of 0.01 and gradient clipping at a norm of 10. The learning rate was warmed up linearly for 270 steps and then reduced using cosine decay. Training used mixed precision on a single NVIDIA L4 GPU. Checkpoints were ranked by the median macro-average Pearson correlation in the validation set.

### Gene-set enrichment analysis

For all GSEA analyses, genes were ranked by gene-wise correlation metrics: macro-averaged Pearson correlation for the H&E-only model, and the change in macro-averaged Pearson correlation relative to the image-only model for the bulk-conditioning analysis. Preranked GSEA was performed using the MSigDB Hallmark collection and marker sets for 30 tumor microenvironmental cell types from PanglaoDB (Liberzon et al. 2015; Subramanian et al. 2005; Franzén et al. 2019). Significance was estimated from 10,000 gene-set permutations, and gene sets with FDR < 0.05 were considered significantly enriched.

### Predicted *HAVCR2* expression features

For each patient, *HAVCR2* expression was predicted from the pretreatment H&E whole-slide image using the H&E-only model with a 56 µm aggregation radius. Each nucleus-centered prediction was normalized as ln(1 + 10⁴ × predicted *HAVCR2* / sum of predictions across all 18,132 genes). Whole-image median expression was calculated across all prediction locations. To quantify variability within the higher-expression portion of each image, we applied Otsu’s method (Otsu 1979) to the distribution of normalized predicted *HAVCR2* values within that image; the H&E pixel intensities were not used. Predictions were binned into a 256-bin equal-width histogram spanning the observed range of each image. The threshold was the bin boundary that maximized the between-class variance of the resulting low- and high-expression classes. This step excludes the many locations with little or no predicted *HAVCR2* expression, which would otherwise dominate the distribution. For predictions at or above the threshold, the CV was calculated as the sample standard deviation divided by the mean. The threshold retained a median of 41.5% of prediction locations per image (interquartile range, 32.3–50.0%). The histogram specification was fixed before outcome analysis and was not tuned. Patients were then classified as high or low for each feature relative to the median across the 121 patients, with values equal to the median classified as low. The same whole-image median and Otsu-selected CV were calculated, with the same normalization and histogram specification, for predicted *PDCD1*, *CTLA4*, *LAG3*, *TIGIT*, *CD274*, *TNFRSF9*, *CD276* and *VEGFA*.

### Clinical survival analysis

Separate delayed-entry Cox proportional-hazards models were fitted for median-high versus median-low measured bulk *HAVCR2* expression, whole-image median predicted *HAVCR2* expression and Otsu-selected predicted *HAVCR2* coefficient of variation (CV). All three models used the same 121 patients and adjusted for age, histology (squamous vs non-squamous), PD-L1 tumor proportion score (≥50% vs <50%), ECOG performance status (≥2 or unknown vs 0–1), liver, brain or bone metastasis at the start of first-line therapy, and specimen type (resection vs biopsy). Seven missing ages were median-imputed to 72 years, and a missing-age indicator was included. Adjusted associations were reported as hazard ratios with 95% confidence intervals and two-sided Cox Wald p values. The Otsu-selected CV model was also fitted, unchanged, for each of the eight other genes, using the same 121 patients, covariates and median split. Correlations between genes across patients were summarized with Spearman’s ρ for whole-image median expression and for Otsu-selected CV. Unadjusted delayed-entry Kaplan–Meier estimates used the same patients and Otsu-selected CV cutoff, with 61 patients in the CV-low group and 60 in the CV-high group; the unadjusted group comparison was tested with a delayed-entry Cox Wald test.

### Lymphocyte-density analysis

Pathology-derived tumor-and-associated-stroma TIL (p-TIL) density was quantified in the rwPFS cohort (Osinski et al. 2025, 2026). Otsu-selected *HAVCR2* CV was compared with p-TIL density in the 114 patients with paired measurements. Seven patients from the survival-analysis population lacked finite p-TIL measurements and were excluded from this correlation analysis. Spearman correlation was calculated from the original paired values. A percentile 95% confidence interval was obtained from 2,000 paired patient-bootstrap resamples.

## Data and code availability

The raw datasets and custom analysis code generated during this study are proprietary to Tempus AI and cannot be made publicly available due to commercial confidentiality.

## Acknowledgements

The authors thank Amrita A. Iyer, PhD, of Tempus AI, Inc., Chicago, IL, for providing editorial support, which was funded by Tempus AI, Inc. in accordance with Good Publication Practice (GPP3) guidelines.

---

**Supplementary Figure 1.**
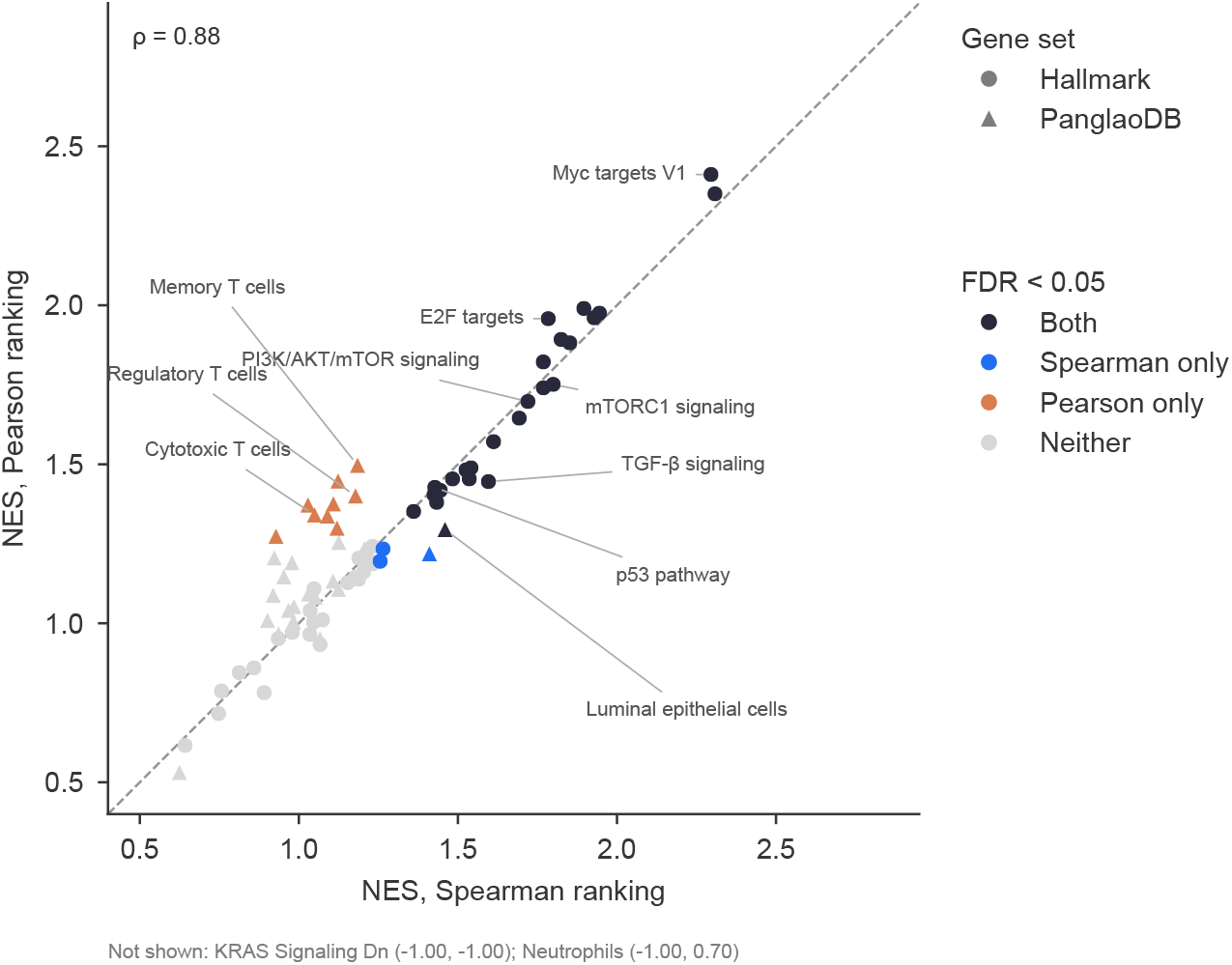
Concordance of GSEA results between Spearman- and Pearson-based VST performance rankings. Normalized Enrichment Scores (NES) for Hallmark pathways (circles) and PanglaoDB cell-type signatures (triangles) calculated from genes ranked by Spearman (x-axis) or Pearson (y-axis) correlation (rho = 0.88; dashed line indicates y = x). Points are colored by significance (FDR < 0.05) in both methods (black), Spearman only (blue), Pearson only (orange), or neither (gray). Outliers outside axis bounds are not shown (KRAS Signaling Dn: −1.00, −1.00; Neutrophils: −1.00, 0.70).

**Supplementary Figure 2.**
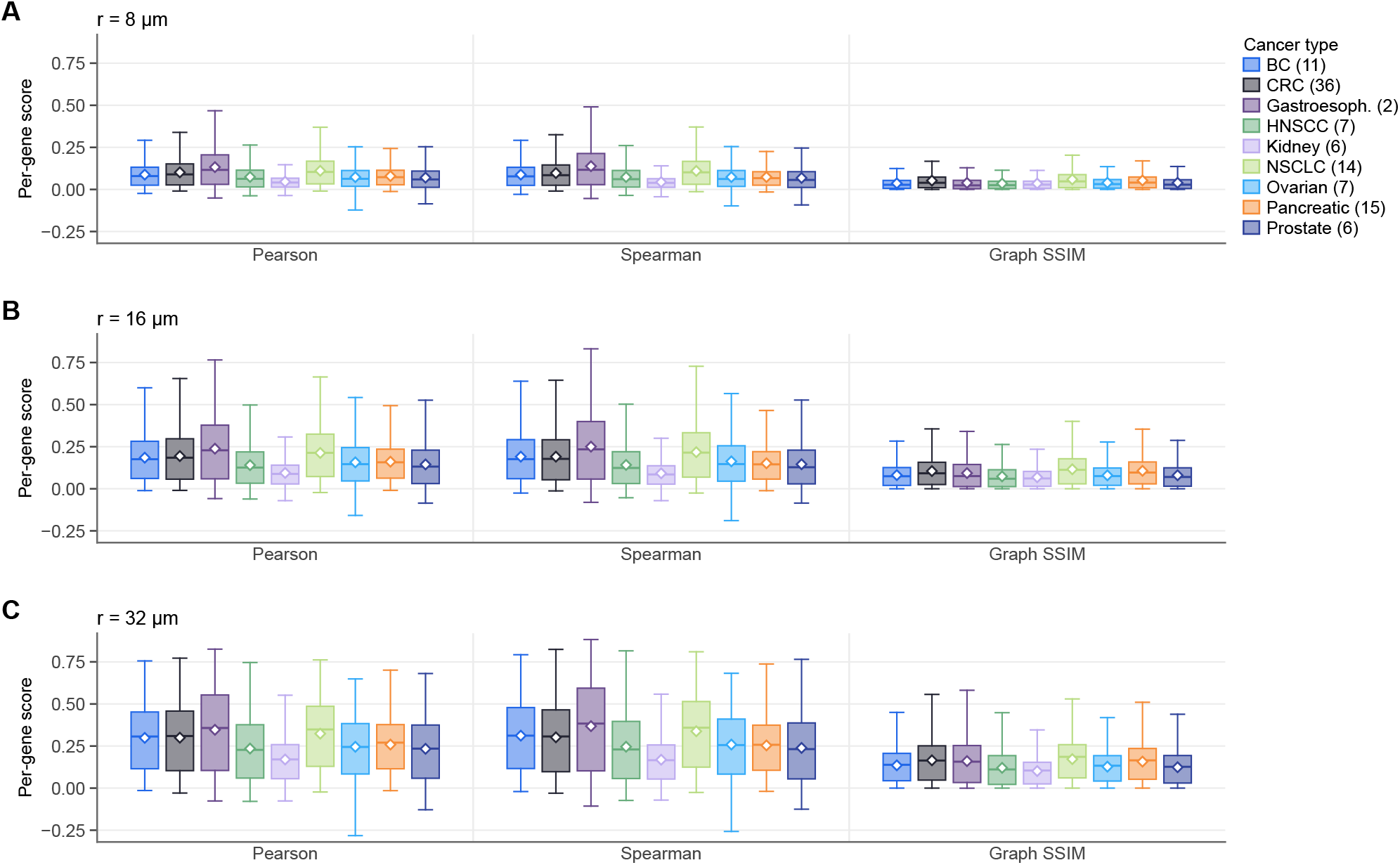
Test-set performance by cancer type at smaller aggregation radii. Gene-level Pearson correlation, Spearman correlation and Graph SSIM for models trained with aggregation radii of (A) 8 µm, (B) 16 µm and (C) 32 µm, stratified by cancer type. For each gene, metrics were computed within each test whole-slide image and averaged across the slides of each cancer type. Boxes show the interquartile range across genes, with the median (solid line) and mean (dashed line). Whiskers extend to 1.5 × the interquartile range, and points beyond the whiskers are shown individually. Numbers in parentheses give the number of test samples per cancer type. Performance at 56 µm is shown in Fig. 1g.

**Supplementary Figure 3.**
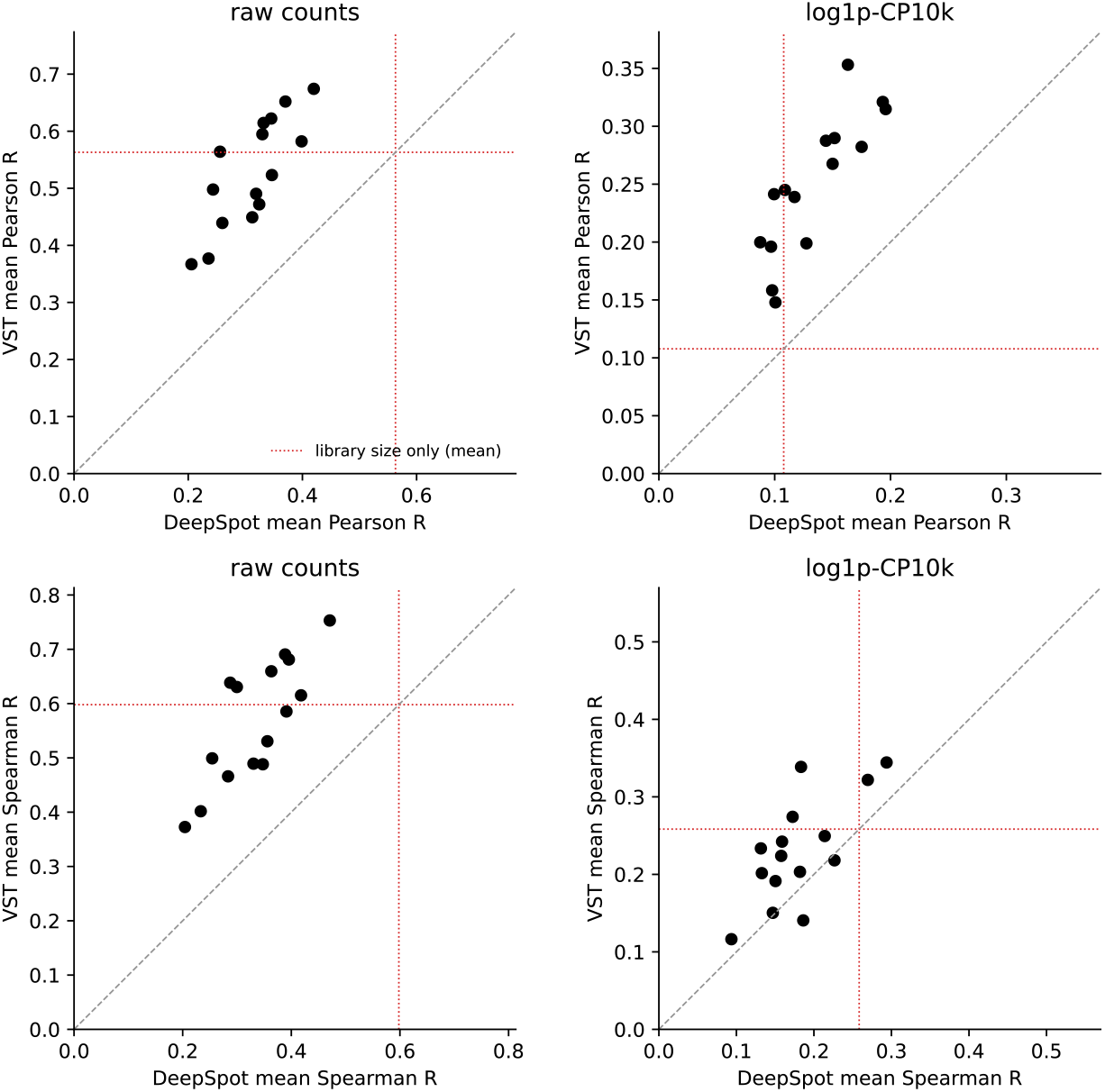
Per-sample comparison of VST and DeepSpot on held-out NSCLC samples. Each point is one of 15 held-out NSCLC samples. Its coordinates are the mean per-gene correlation between predicted and measured expression (top row, Pearson; bottom row, Spearman), computed across the same 5,000 cells and 4,780–4,782 genes for both models. Ground truth is each gene’s expression counts summed over all neighboring cells within a 56 µm radius of each cell. Red dotted lines show the mean across samples of a baseline that predicts every gene as the cell’s library size (the baseline for each sample is not shown to avoid clutter). Grey dashed line, y = x. Left: raw counts. These are dominated by each cell’s library size (total counts summed over all genes and over all cells within 56 µm), so any prediction that tracks total RNA correlates with almost every gene. DeepSpot’s predictions remain log-normalised. Right: log1p-CP10k, log(1 + 10⁴ · count / library size), applied to the ground truth and to VST’s predictions. This removes most of the library-size signal, leaving a more gene-specific target. VST outperformed DeepSpot in 15/15 samples on both raw counts and log1p-CP10k Pearson (P = 6.1 × 10⁻⁵, Wilcoxon signed-rank), and in 13/15 on log1p-CP10k Spearman (P = 0.002). The baseline exceeded both models on raw counts. On log1p-CP10k Pearson, VST beat its sample’s baseline in 15/15 samples while DeepSpot beat its baseline for only 6/15 samples.

**Supplementary Figure 4.**
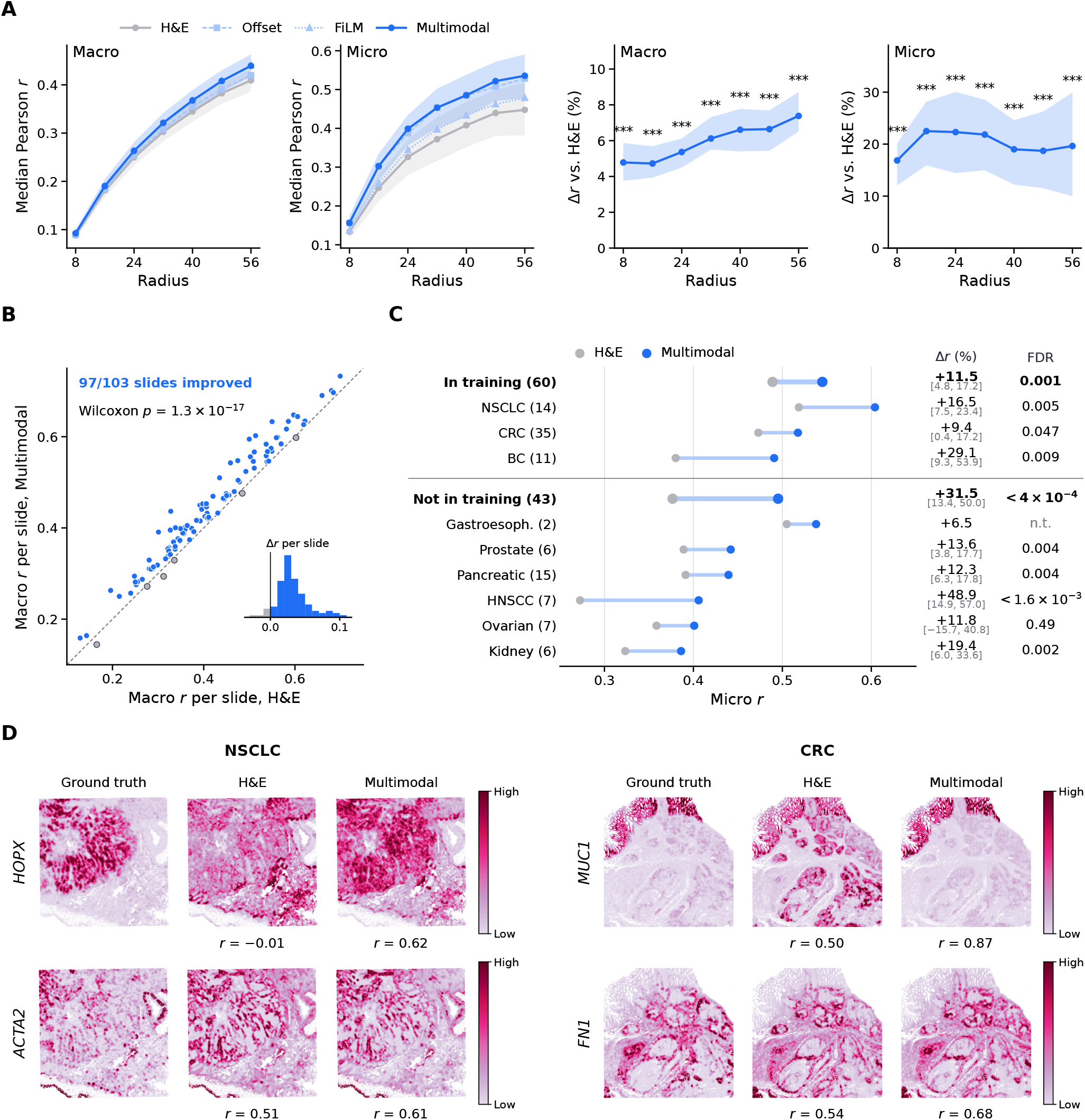
Multimodal performance across spatial scales, individual samples, and cancer cohorts. (A) Median macro- and micro-averaged Pearson r across genes for the H&E-only, offset-only, FiLM-only, and multimodal models across aggregation radii of 8–56 µm (left two panels), and relative percentage improvement of the multimodal model over H&E (right two panels; n = 103 test samples). Shaded bands indicate 95% CIs from 10,000 paired bootstrap draws across samples (***p < 0.001, two-sided paired bootstrap). (B) Per-slide median Pearson r at 56 µm for the multimodal model versus the H&E-only model across 103 held-out test slides (blue, improved; gray, unchanged or decreased; dashed line, y = x; two-sided paired Wilcoxon signed-rank test). Inset shows the distribution of per-slide Δr. (C) Median micro-averaged Pearson r at 56 µm for the H&E-only (gray) and multimodal (blue) models across cancer cohorts included in training (n = 60) and absent from training (n = 43), formatted as in Figure 4E. Right columns report relative percentage change [95% CI] and Benjamini–Hochberg FDR from 10,000 paired bootstrap draws across samples (n.t., not tested, n < 5). (D) Ground-truth and predicted spatial expression maps (1st–99th percentile scale) at 56 µm for tumor and stromal markers in held-out NSCLC (*HOPX*, *ACTA2*) and CRC (*MUC1*, *FN1*) resection samples, with within-sample Pearson r shown beneath each prediction.

**Supplementary Figure 5.**
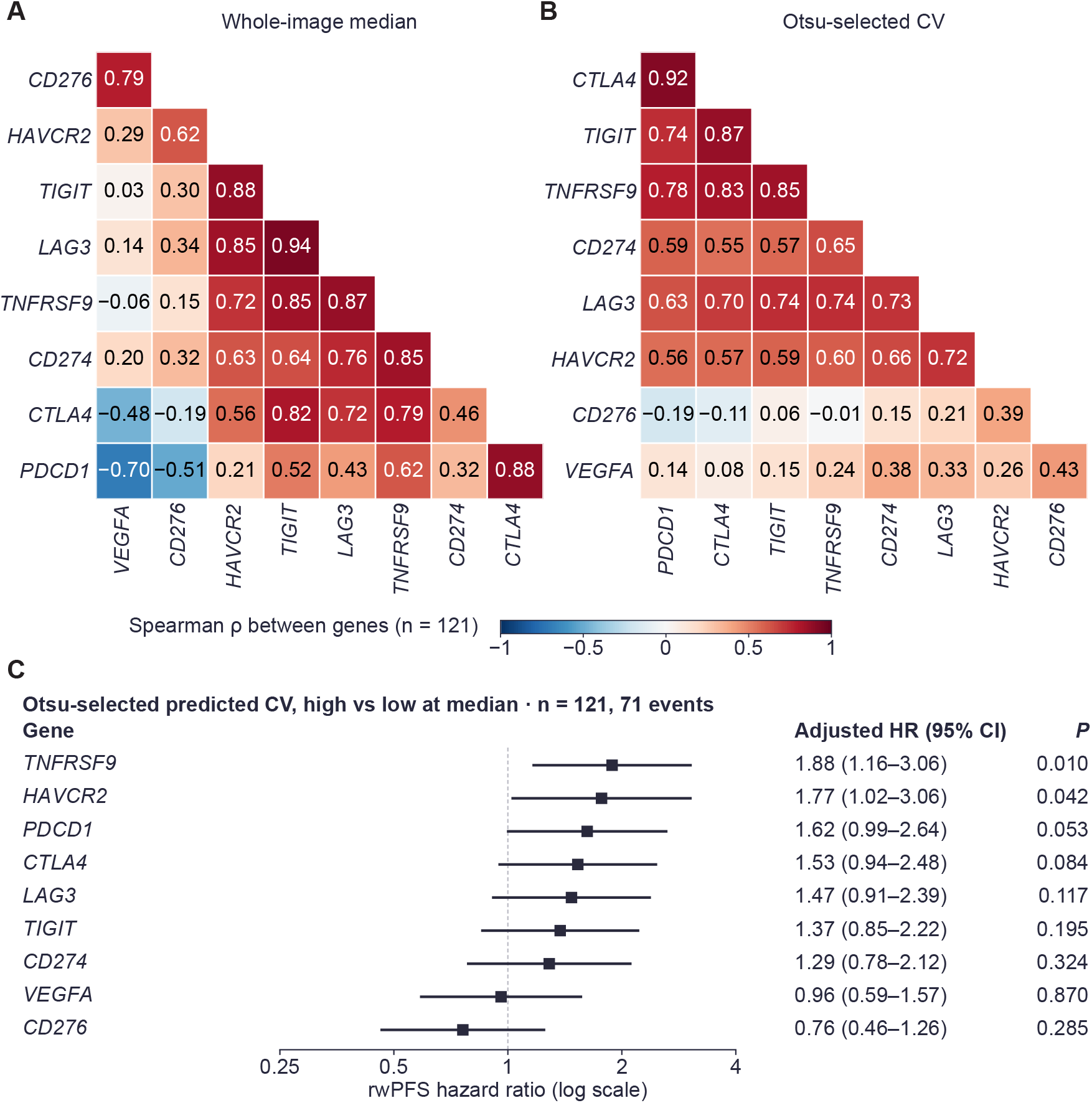
Spatial heterogeneity of nine predicted immune-related genes and its association with clinical outcome. (A) Pairwise Spearman correlations between genes of whole-image median predicted expression across the 121 patients. Observation-level predictions were normalized as ln(1 + 10,000 × predicted gene expression / sum of predictions across 18,132 genes). Numbers in each cell give ρ, and colors use a fixed scale from −1 to 1. Genes are ordered by hierarchical clustering (average linkage on 1 − ρ, with optimal leaf ordering) for display only, so the order differs between panels A and B. (B) As in a, for Otsu-selected predicted CV. For each gene and image, an Otsu threshold was determined from 256 equal-width histogram bins of the normalized predictions. CV was calculated among predictions at or above the threshold as their sample standard deviation divided by their arithmetic mean, as for *HAVCR2* in Fig. 5B. (C) Separate adjusted delayed-entry Cox models comparing median-high versus median-low Otsu-selected predicted CV for each gene, in the same 121 patients with 71 rwPFS events. Values strictly above each gene’s 121-patient median were classified as high and ties as low. Models adjusted for age (with a missing-age indicator), histology, PD-L1 category, ECOG performance status, liver, brain or bone metastasis, and specimen type. The HAVCR2 row corresponds to Fig. 5B. Genes are ordered by hazard ratio. Squares and horizontal bars indicate hazard ratios and 95% confidence intervals on a log scale; the dashed vertical line indicates a hazard ratio of 1. Displayed p-values are nominal two-sided Cox Wald p-values. *HAVCR2*, TIM-3; *PDCD1*, PD-1; *CD274*, PD-L1; *CTLA4*, CTLA-4; *LAG3*, LAG-3; *TNFRSF9*, 4-1BB (CD137); *CD276*, B7-H3; *VEGFA*, VEGF-A; CV, coefficient of variation; rwPFS, real-world progression-free survival.

**Supplementary Table 1 | Visium HD Cohort Overview**

**Supplementary Table 2 | VST gene lists**

